# In-depth longitudinal profiling of systemic and mucosal immune responses to SARS-CoV-2 infection and vaccination

**DOI:** 10.64898/2026.12.23.26371378

**Authors:** Anass Abbad, Charles Gleason, Brian Lerman, Temima Yellin, Jordan Ehrenhaus, Miriam Fried, Morgan van Kesteren, Jacob Mischka, Hyun-Min Kang, Brian Monahan, Disha Bhavsar, Gagandeep Singh, Harkirat Sandhu, Komal Srivastava, Zain Khalil, Ana Silvia Gonzalez-Reiche, Ana Fernández-Sesma, Harm van Bakel, Lubbertus C.F. Mulder, Viviana Simon, Florian Krammer

## Abstract

Repeated mRNA vaccination against severe acute respiratory syndrome coronavirus 2 (SARS-CoV-2) reshapes the magnitude, subclass composition, and functionality of the spike-specific antibody response, but how these immune responses evolve over the years and differ according to baseline infection status remains incompletely defined. We analyzed 932 sera from 30 adults (15 infection-naïve and 15 infected before vaccination) and 891 saliva from 60 adults (30 infection-naïve and 30 infected before vaccination) collected in the longitudinal observational PARIS (Protection Associated with Rapid Immunity to SARS-CoV-2) cohort over three and a half years. We measured twenty serological parameters including spike- and receptor-binding domain (RBD)-binding IgG subclasses, live-virus neutralization, SARS-CoV-1 pseudotype cross-neutralization, antibody-dependent cellular cytotoxicity (ADCC), mucosal IgA, and anti-polyethylene glycol (PEG) antibodies, and modeled their durability with a mixed-effects model anchored to the post–dose 3 peak.

Spike-specific IgG4 antibodies were already detectable after the two-dose primary series in infection-naïve individuals and were further amplified by each subsequent dose. Whether the IgG4 class switch has functional consequences remains unresolved. Spike binding IgG3 antibodies decayed fastest of any subclass. Pre-vaccination infection was associated with slower decay and higher peak neutralization, SARS-CoV-1 cross-neutralization, and ADCC antibody responses. Anti-PEG antibodies were induced specifically by the mRNA-1273 vaccine but generally were not further boosted by infection or additional immunizations. Saliva spike-binding IgG tracked with the serum IgG response at substantially lower magnitude in both groups, whereas saliva secretory IgA was induced inconsistently by intramuscular vaccination and was most apparent after breakthrough infection. These findings define the divergent multi-year trajectories of SARS-CoV-2 vaccine-driven versus hybrid humoral immunity in a cohort of adults followed continuously since the beginning of the pandemic.

## Introduction

The mRNA vaccines BNT162b2 (Pfizer-BioNTech) and mRNA-1273 (Moderna) were highly effective against symptomatic severe acute respiratory syndrome coronavirus 2 (SARS-CoV-2) infection in their pivotal trials and have since been administered as repeated primary and booster doses to billions of people [1, 2]. Antibody responses elicited by infection and by mRNA vaccination are now known to be long lasting, following an initial waning phase that transitions into a more stable plateau. Booster doses and breakthrough infections further modulate both the magnitude and the durability of these responses [3, 4]. Most longitudinal studies have focused on total spike- or receptor binding domain (RBD)-binding IgG and neutralizing antibodies, while the durability of individual IgG subclasses and of Fc-dependent effector functions over multi-year timeframes have not been as well characterized.

Repeated antigen exposure through mRNA vaccination drives an unusual class switch toward spike-specific IgG4, a noninflammatory IgG subclass that poorly engages Fcγ receptors and complement [5, 6]. This shift has been reported to appear after multiple vaccine doses, but it is not observed after adenoviral-vector vaccination [5, 7]. IgG4 is a poor mediator of Fc-dependent phagocytosis and complement deposition. Additionally, it can compete with inflammatory subclasses for antigen and engage the inhibitory receptor FcγRIIb. Skewing of the spike-specific repertoire from IgG1 and IgG3 toward IgG4 could therefore alter the functional quality of vaccine-induced immunity, although the in vivo consequences remain unresolved [5, 6]. Notably, the magnitude of the IgG4 switch has been reported to depend on an individual’s prior infection history, with infection before mRNA vaccination yielding a subclass pattern that resembles that of infection or vector vaccination rather than that of infection-naïve mRNA vaccinees [8]. Such IgG4 skewing is neither novel to SARS-CoV-2 nor without a direct viral precedent. In the VAX003 human immunodeficiency virus 1 (HIV-1) vaccine trial, repeated boosting with gp120 recombinant protein vaccine selectively favored IgG4 and produced monofunctional antibodies with diminished Fc-effector coordination, in contrast to the IgG3-driven polyfunctional response elicited by the related RV144 regimen [9]. More broadly, prolonged or repeated antigen exposure has long been recognized to drive an IgG4-restricted response, as in allergen immunotherapy, reflecting subclass selection that is governed by the frequency and form of antigen exposure rather than by the pathogen itself [10]. A comparable IgG4 bias follows natural infections in which antigen persists, including Ebola virus disease [11] and *Puumala orthohantavirus* infection [12].

Pre-existing immunity established by infection before vaccination (hybrid immunity) generally produces higher and more durable binding and neutralizing antibody titers than vaccination of infection-naïve individuals [4]. How this baseline status shapes the full breadth of the humoral response, including IgG subclass composition, cross-reactive neutralization of related sarbecoviruses, antibody avidity [13], mucosal IgG and secretory IgA (sIgA) [14, 15] and antibody dependent cellular cytotoxicity (ADCC) antibodies as well as anti-mRNA formulation polyethylene glycol (PEG) antibodies [16, 17], across several years and multiple booster doses and or breakthrough infections has not been comprehensively investigated within a single cohort.

Here we followed 30 individuals for 3.5 years, stratified by whether they were infected before their first vaccine dose, and measured twenty serological parameters in serially collected serum and saliva. We anchored each analyte to its post–dose 3 (first booster) peak and estimated a single decay rate per analyte, together with the effects of subsequent exposures and of pre-vaccination infection. This design allowed us to compare the trajectories of vaccine-driven and hybrid humoral immunity and to position the IgG4 class switch within the broader functional landscape of the antibody response.

## Results

### A comprehensively sampled 3.5-year cohort stratified by baseline infection status

We prospectively evaluated the humoral immune responses among 30 adult participants (mean age 43 years, 67% female) from baseline in the first year of the pandemic (2020) through 3.5 year post initial vaccination. Fifteen were infection-naïve and fifteen had a documented SARS-CoV-2 infection (ancestral strain, pre-Omicron lineages) at baseline, before their first mRNA vaccination. Participants received SARS-CoV-2 mRNA vaccine (67% BNT162b2, 33% mRNA-1273) with individually variable primary and booster schedules extending up to a fifth dose (**Table 1**). A subset experienced one or more breakthrough infections (**Table 2**). Serum was collected longitudinally for approximately three and a half years, yielding 932 samples (median 31 per participant; range, 22–41). Each sample was classified by the participant’s exposure state at collection, defined by the most recent exposure at least 7 days earlier: pre–dose 2, dose 2, dose 3, breakthrough infection 1, dose 4, breakthrough infection 2, or dose 5, and by baseline exposure status (vaccine-first or infection-first), with breakthrough infection further subdividing each trajectory. These labels denote the immunological context of each sample rather than fixed enrollment groups, and the number of participants per state varies accordingly (**Fig. 1** and **Table 2**). For every analyte we display longitudinal trajectories across the seven exposure states and summarize magnitude and durability with a participant-level mixed-effects model anchored to the post–dose 3 peak. Fold-changes and decay estimates with confidence intervals are reported in **Table 3**.

**Fig. 1.**
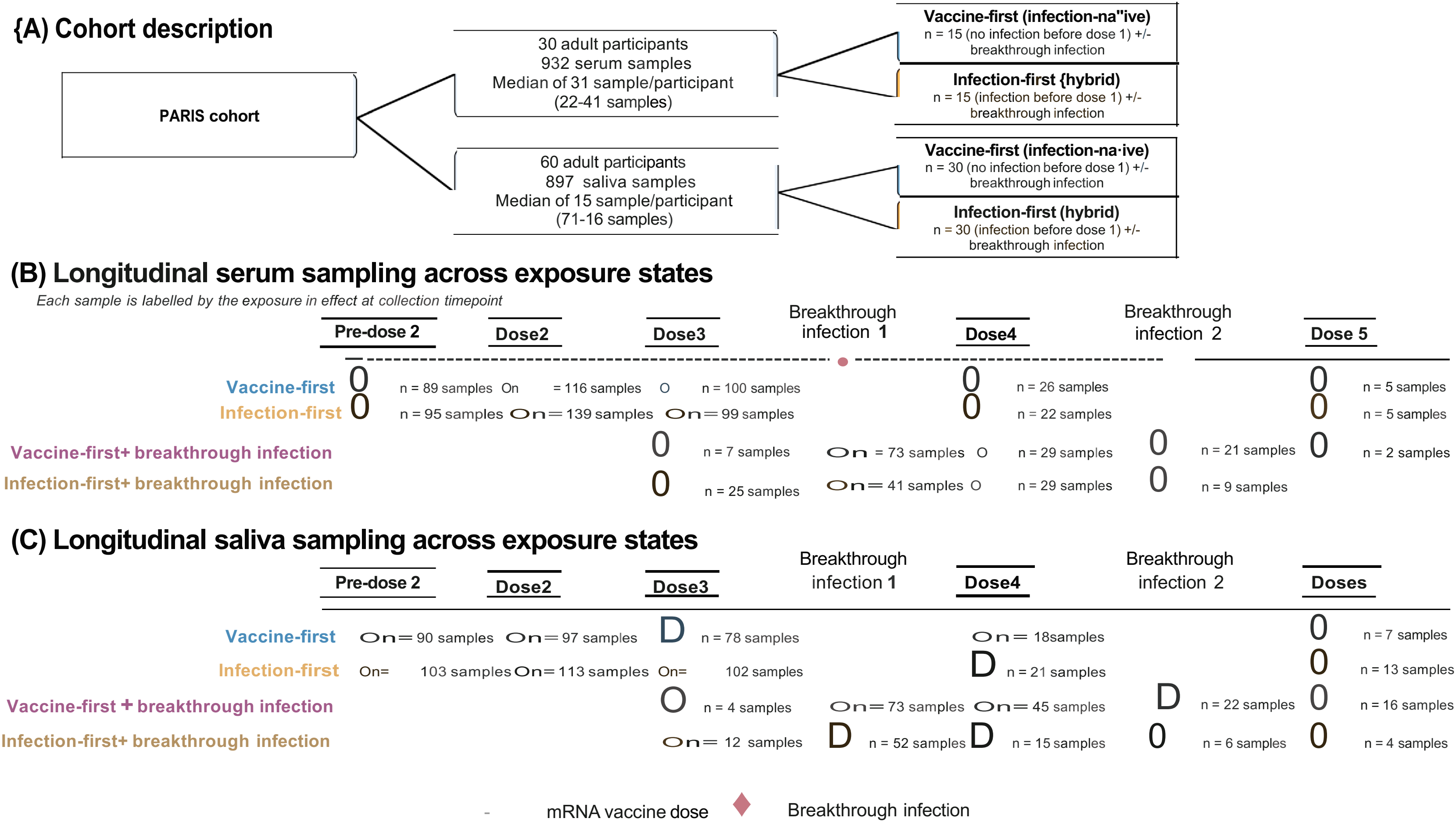
Cohort composition and longitudinal sampling scheme. (**A**) Participants were drawn from the longitudinal observational PARIS cohort. Thirty adults contributed 932 longitudinal serum samples (median, 31 per participant; range, 22–41) and sixty adults contributed 891 saliva samples (median, 15 per participant; range, 11-16). Participants were stratified according to baseline infection status into two groups: vaccine-first (infection-naïve, n = 15 and n = 30 respectively) and infection-first (prior SARS-CoV-2 infection before the first vaccine dose, n = 15 and n = 30 respectively) groups; each group was further subdivided by the occurrence of subsequent breakthrough infection. Participants received either BNT162b2 =or mRNA-1273 mRNA vaccine, followed on individually variable schedules. (**B**) Longitudinal serum sampling and (**C**) longitudinal saliva sampling across the seven exposure states throughout the study (pre–dose 2 through dose 5). Grey rectangles denote mRNA vaccine doses and red virions denote breakthrough infections. Each serum sample is assigned to the exposure state in effect at the time of collection; the four trajectory groups therefore reflect exposure history rather than fixed enrollment arms, and the number of samples (n) contributing to each group and state is indicated.

**Table 1.** Demographic information for the participants from whom sera or saliva were included in analysis. Age, sample count, sex, race, ethnicity, and primary vaccine type for all participants in both serology and saliva cohorts.

|  | Biospecimen: Sera |  |  | Biospecimen: Saliva |  |  |
|  | **Vaccine First<br>(n=15)** | **Infection First<br>(n=15)** | **Total<br>(n=30)** | **Vaccine First<br>(n=30)** | **Infection First<br>(n=30)** | **Total<br>(n=60)** |
|---|---|---|---|---|---|---|
| **Age** |  |  |  |  |  |  |
| Median [Range] | 38 [30-50] | 39 [30-50] | 38 [30-50] | 37 [26-58] | 37 [23-68] | 37 [23-68] |
| **Sample Count** |  |  |  |  |  |  |
| Median [Range] | 32 [24-39] | 30 [22-41] | 31 [22-41] | 15 [11-16] | 15 [11-16] | 15 [11-16] |
| **Sex at Birth** |  |  |  |  |  |  |
| Female | 10 (67%) | 10 (67%) | 20 (67%) | 21 (70%) | 18 (60%) | 39 (65%) |
| Male | 5 (33%) | 5 (33%) | 10 (33%) | 9 (30%) | 12 (40%) | 21 (35%) |
| **Race** |  |  |  |  |  |  |
| Black or African American | 0 (0%) | 2 (13%) | 2 (7%) | 1 (3%) | 2 (7%) | 3 (5%) |
| Asian | 1 (7%) | 3 (20%) | 4 (13%) | 2 (7%) | 4 (13%) | 6 (10%) |
| Caucasian | 12 (80%) | 9 (60%) | 21 (70%) | 25 (83%) | 20 (67%) | 45 (75%) |
| More than one race | 1 (7%) | 1 (7%) | 2 (7%) | 1 (3%) | 1 (3%) | 2 (3%) |
| Other/Missing | 1 (7%) | 0 (0%) | 1 (3%) | 1 (3%) | 3 (10%) | 4 (7%) |
| **Ethnicity** |  |  |  |  |  |  |
| Not Hispanic or Latino | 14 (93%) | 13 (87%) | 27 (90%) | 28 (93%) | 26 (87%) | 54 (90%) |
| Hispanic or Latino | 1 (7%) | 2 (13%) | 3 (10%) | 2 (7%) | 4 (13%) | 6 (10%) |
| **Vaccine Type** |  |  |  |  |  |  |
| Moderna | 5 (33%) | 5 (33%) | 10 (33%) | 12 (40%) | 10 (33%) | 22 (37%) |
| Pfizer | 10 (67%) | 10 (67%) | 20 (67%) | 18 (60%) | 19 (63%) | 37 (62%) |
| Johnson & Johnson | 0 (0%) | 0 (0%) | 0 (0%) | 0 (0%) | 1 (3%) | 1 (2%) |

**Table 2.**
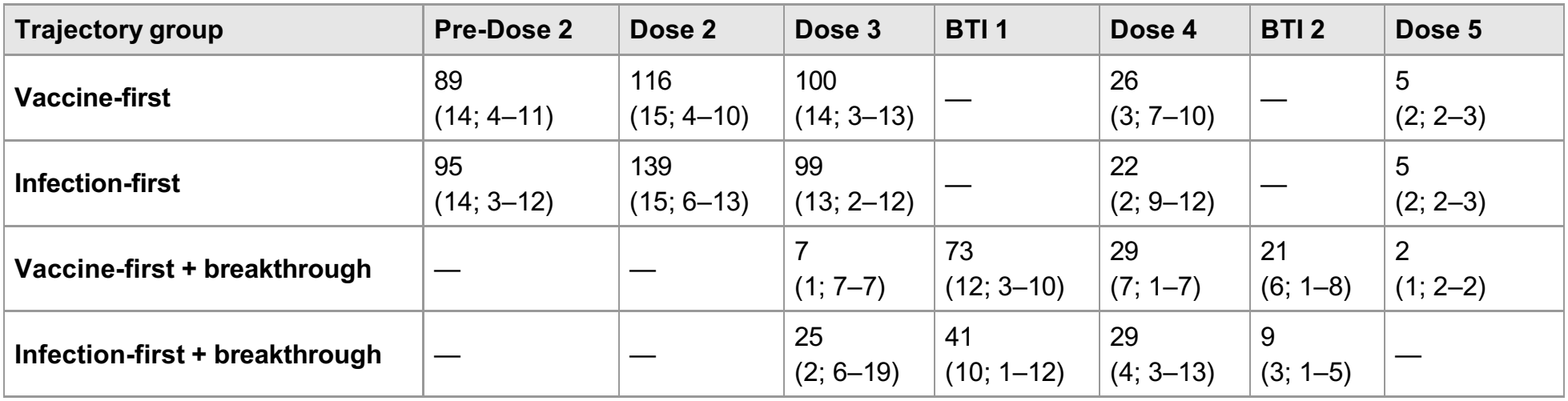
Sera and number of unique participants shown by trajectory group and exposure state. Number of serum samples (n) and, in parentheses, contributing participants (N) with the per-participant sample range, for each of the four trajectory groups across the seven exposure states. Trajectory groups reflect the exposure state in effect at sampling; the same participant contributes to different groups over time. Dashes indicate states with no samples. BTI, breakthrough infection.

| **Trajectory group** | **Pre-Dose 2** | **Dose 2** | **Dose 3** | **BTI 1** | **Dose 4** | **BTI 2** | **Dose 5** |
|---|---|---|---|---|---|---|---|
| **Vaccine-first** | 89<br>(14; 4–11) | 116<br>(15; 4–10) | 100<br>(14; 3–13) | — | 26<br>(3; 7–10) | — | 5<br>(2; 2–3) |
| **Infection-first** | 95<br>(14; 3–12) | 139<br>(15; 6–13) | 99<br>(13; 2–12) | — | 22<br>(2; 9–12) | — | 5<br>(2; 2–3) |
| **Vaccine-first + breakthrough** | — | — | 7<br>(1; 7–7) | 73<br>(12; 3–10) | 29<br>(7; 1–7) | 21<br>(6; 1–8) | 2<br>(1; 2–2) |
| **Infection-first + breakthrough** | — | — | 25<br>(2; 6–19) | 41<br>(10; 1–12) | 29<br>(4; 3–13) | 9<br>(3; 1–5) | — |

**Table 3.** Mixed-effects model estimates of serum antibody magnitude, durability, and exposure effects. For each serological parameter, estimates were derived from a participant-level linear mixed-effects model fit on the full cohort with pre-vaccination infection status as a covariate and a random intercept per participant; the infection contrast is therefore an adjusted term rather than a separate per-group fit. Peak values (post–dose 3) are given in assay units [area under the curve (AUC), 50% inhibitory dilution (ID50), or avidity index (%)] with 95% confidence intervals. Decay is reported as a single global slope (log_2_ fold-change per year): the vaccine-first decay rate is the model reference, Δdecay is the change in decay rate associated with prior infection (positive values indicate slower decay; equivalent to the "Infection Pre-Vaccine Decay Rate Impact" term), and the infection-first decay rate is derived as their sum. Approximate half-life (in months) is calculated as 12 / |decay rate| and is shown for each group. Because the model estimates a single decay slope, these values represent average post–dose 3 decay rather than plateau half-lives. The column Prior infection: peak (FC) represents the fold-change in the post–dose 3 peak for infection-first relative to vaccine-first participants, and "Dose 4" is the fold-change in peak associated with a fourth dose relative to the post–dose 3 reference. p-values are calculated from the mixed-effect model. Derived infection-first rates are point estimates; confidence intervals for the reference decay and Δdecay terms are provided in Table S1. Spike-specific IgM was not modeled owing to insufficient detectable values.

| **Analyte (assay unit)** | **Peak post–dose 3 [95% CI]** | **Prior infection: peak (FC)** | **Vaccine-first decay (log2/yr)** | **Prior infection: Δdecay (log2/yr)** | **Infection-first decay (log2/yr)†** | **Apparent t½ vaccine-first (mo)** | **Apparent t½ infection-first (mo)** | **Dose 4 (FC)** |
|---|---|---|---|---|---|---|---|---|
| Spike IgG (AUC) | 4232 [2987–6066] | 0.97 (p=0.901) | -4.11 | +2.62 (p<0.001) | -1.49 | 2.9 | 8.1 | 1.60 (p<0.001) |
| RBD IgG (AUC) | 1624 [927–2933] | 0.43 (p=0.041) | -5.04 | +4.12 (p<0.001) | -0.92 | 2.4 | 13 | 1.11 (p=0.456) |
| WA.1 neutralization (ID50) | 222 [159–315] | 2.82 (p<0.001) | -3.8 | +2.69 (p<0.001) | -1.11 | 3.2 | 10.8 | 1.37 (p<0.001) |
| SARS-CoV-2 pseudovirus neut. (ID50) | 883 [538–1460] | 2.15 (p=0.037) | -3.41 | +2.13 (p<0.001) | -1.28 | 3.5 | 9.4 | 1.42 (p=0.025) |
| SARS-CoV-1 pseudovirus neut. (ID50) | 106 [55–205] | 1.57 (p=0.325) | -5.94 | +4.38 (p<0.001) | -1.56 | 2.0 | 7.7 | 1.31 (p=0.221) |
| Spike IgA (AUC) | 36 [16–81] | 4.81 (p=0.014) | -5.59 | +3.64 (p<0.001) | -1.95 | 2.1 | 6.2 | 1.12 (p=0.335) |
| Spike IgG1 (AUC) | 1204 [734–1988] | 1.16 (p=0.685) | -6.66 | +4.95 (p<0.001) | -1.71 | 1.8 | 7 | 1.21 (p=0.026) |
| Spike IgG2 (AUC) | 23 [9–53] | 0.06 (p<0.001) | -7.42 | +6.22 (p<0.001) | -1.2 | 1.6 | 10 | 2.88 (p<0.001) |
| Spike IgG3 (AUC) | 119 [46–322] | 0.17 (p=0.016) | -15.3 | +11.34 (p<0.001) | -3.96 | 0.8 | 3 | 1.89 (p<0.001) |
| Spike IgG4 (AUC) | 5144 [1372–19690] | 0.04 (p=0.001) | -4.64 | +2.71 (p<0.001) | -1.93 | 2.6 | 6.2 | 2.62 (p<0.001) |
| WT avidity (%) | 0.49 [0.43–1] | 0.97 (p=0.769) | -0.57 | +0.41 (p=0.018) | -0.16 | 21.1 | 75 | 1.06 (p=0.062) |
| XBB.1.5 avidity (%) | 0.34 [0.27–0] | 0.82 (p=0.152) | -0.72 | +0.69 (p=0.008) | -0.03 | 16.7 | 400 | 0.88 (p=0.006) |
| ADCC (AUC) | 1193 [371–3798] | 25.84 (p<0.001) | -1.7 | +0.58 (p=0.635) | -1.12 | 7.1 | 10.7 | 1.56 (p=0.069) |
| Anti-PEG (AUC) | 39 [16–93] | 0.59 (p=0.402) | -0.7 | +0.0 (p=0.992) | -0.7 | 17.1 | 17.1 | 1.20 (p=0.037) |
| Influenza A(H1) HA (AUC) | 2662 [1651–4232] | 1.25 (p=0.482) | -1.07 | +0.49 (p=0.05) | -0.58 | 11.2 | 20.7 | 1.10 (p=0.055) |
| Influenza A(H3) HA (AUC) | 4831 [3277–7020] | 0.82 (p=0.451) | -0.46 | +0.25 (p=0.172) | -0.21 | 26.1 | 57.1 | 1.10 (p=0.004) |
| Influenza B HA (AUC) | 4330 [3165–5873] | 1.12 (p=0.608) | -0.4 | +0.05 (p=0.796) | -0.35 | 30 | 34.3 | 1.28 (p<0.001) |

### Hybrid immunity yields superior early binding, neutralization, and IgA antibody responses

After the first dose but before the second, participants with prior infection had moderate spike-binding IgG, RBD-binding IgG, and ancestral SARS-CoV-2 neutralizing antibodies. In contrast, infection-naïve participants were at or near the limit of detection, and spike-specific IgA was undetectable across the cohort (**Fig. 2**, pre–dose 2). Over the initial two-dose regimen, all four antibody responses in both groups, but hybrid-immune participants reached higher binding and neutralizing magnitudes and mounted a strong spike-specific IgA response, whereas vaccination alone induced spike-specific IgA in only 9/15 participants and at lower levels; vaccine-only participants also showed faster waning of RBD binding, with some titers decreasing to the limit of detection (**Fig. 2**, dose 2).

**Fig. 2.**
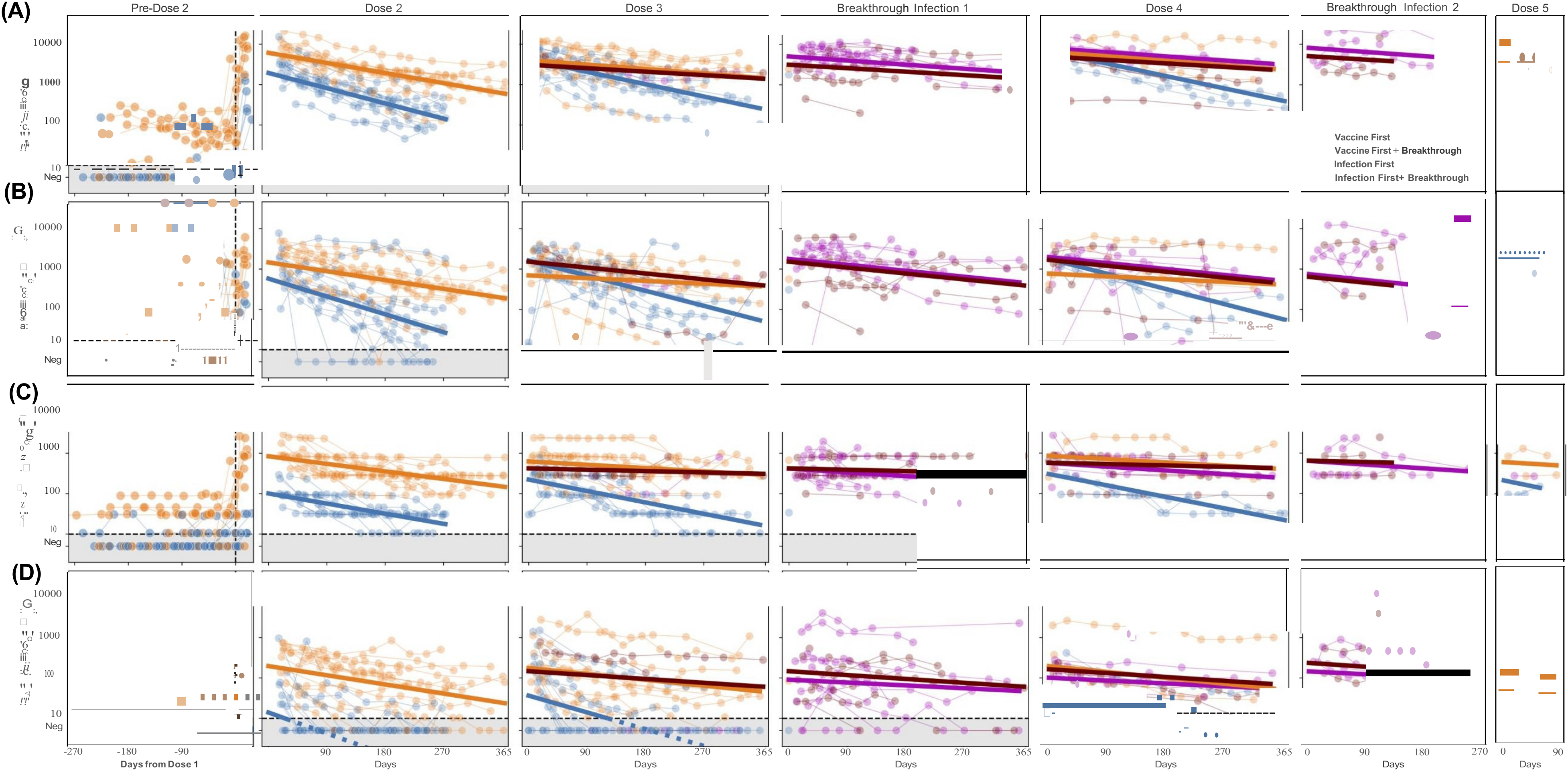
SARS-CoV-2 spike and RBD binding, live-virus neutralization, and IgA responses across exposure states. Longitudinal trajectories of SARS-CoV-2 (**A**) spike-specific IgG, (**B**) RBD-specific IgG, (**C**) WA.1 live-virus neutralization, and (**D**) spike-specific IgA, shown across the seven exposure states (columns). Binding responses are reported as area under the curve (AUC) and neutralization as the 50% inhibitory dilution (ID_50_). Each point represents one serum sample, colored by trajectory group (vaccine-first, blue; vaccine-first with breakthrough, magenta; infection-first, orange; infection-first with breakthrough, brown); thin lines connect longitudinal samples from the same participant. Bold lines show linear regression fits with shaded 95% confidence intervals. In the pre–dose 2 panel, the x-axis indicates days from the first vaccine dose and the dashed vertical line marks dose 1; in all other panels, the x-axis indicates days since the corresponding exposure. Values below the limit of detection (LoD) are plotted as "Neg." Model-derived peak, decay, and exposure estimates are shown in Table 3.

A third mRNA vaccine dose (first booster) equalized the response: both groups reached similarly high binding and neutralizing titers, with a larger fold-increase in infection-naïve participants and a moderate, ceiling-limited induction in hybrid-immune participants with pre-existing high antibody titers (**Fig. 2**, dose 3). This convergence is captured by the mixed-effect model in which participants with prior infection had comparable (spike fold-change in peak value 0.97, p = 0.901) or lower (RBD 0.43, p=0.041) post–dose 3 binding peaks, yet was associated with significantly slower decay of both measures (p < 0.001; **Table 3**). This corresponded to a roughly two- to threefold longer half-life in infection-first participants, exhibiting slower decay rates (log2 fold-change per year, vaccine-first versus infection-first): spike IgG, −4.11 versus −1.49 (∼2.9 versus ∼8.1 months); RBD IgG, −5.04 versus −0.92 (∼2.4 versus ∼13 months); ancestral SARS-CoV-2 neutralization, −3.8 versus −1.11 (∼3.2 versus ∼10.8 months); and IgA, −5.59 versus −1.95 (∼2.1 versus ∼6.2 months) (all p < 0.001; Table 3). The hybrid immunity advantage was retained at peak for neutralization, with ancestral strain (Washington-1; WA.1) neutralizing antibodies peaking 2.82-fold higher in infection-first participants (p < 0.001); a fourth dose re-elevated spike binding 1.6-fold and WA.1 neutralization 1.37-fold (both p < 0.001). Systemic spike-specific IgA remained poorly induced by vaccination even after the third dose, absent in most infection-naïve participants and displaying moderate levels in hybrid-immune participants. A first breakthrough infection equalized binding and neutralization between groups and elicited spike IgA in most participants (**Fig. 2**, breakthrough infection 1). Among participants boosted to a fourth dose without a breakthrough infection, binding and neutralizing titers increased only modestly, and vaccine-only participants then waned faster than those with a prior infection; responses after a fifth dose or a second breakthrough did not differ substantially from the post–dose 4 state (**Fig. 2**, dose 4 to dose 5).

### Spike-specific IgG4 appears after the primary series and accumulates with each dose in infection-naïve individuals

Dividing the spike-specific binding response into IgG subclasses revealed a sharp divergence in induction and durability (**Fig. 3**). The response was dominated by IgG1 and, at lower levels, IgG3; hybrid-immune participants had higher IgG1 levels that declined slower than infection-naïve participants (decay rate −1.71 versus −6.66 log2/year; half-life of 7.0 versus 1.8 months, infection-first versus vaccine-first; p < 0.001). Both groups reached comparable IgG1 peaks, but IgG1 waned faster in infection-naïve participants. While prior infection extended its half-life over 3-fold (decay rate −15.3 versus −3.96 log2/year; 0.8 versus 3.0 months; p < 0.001), IgG3 remained the fastest-decaying subclass in both groups. The presence of IgG2 was largely restricted to infection-naïve participants after the first mRNA booster dose (dose 3) and was largely undetectable in hybrid-immune participants throughout all timepoints.

**Fig. 3.**
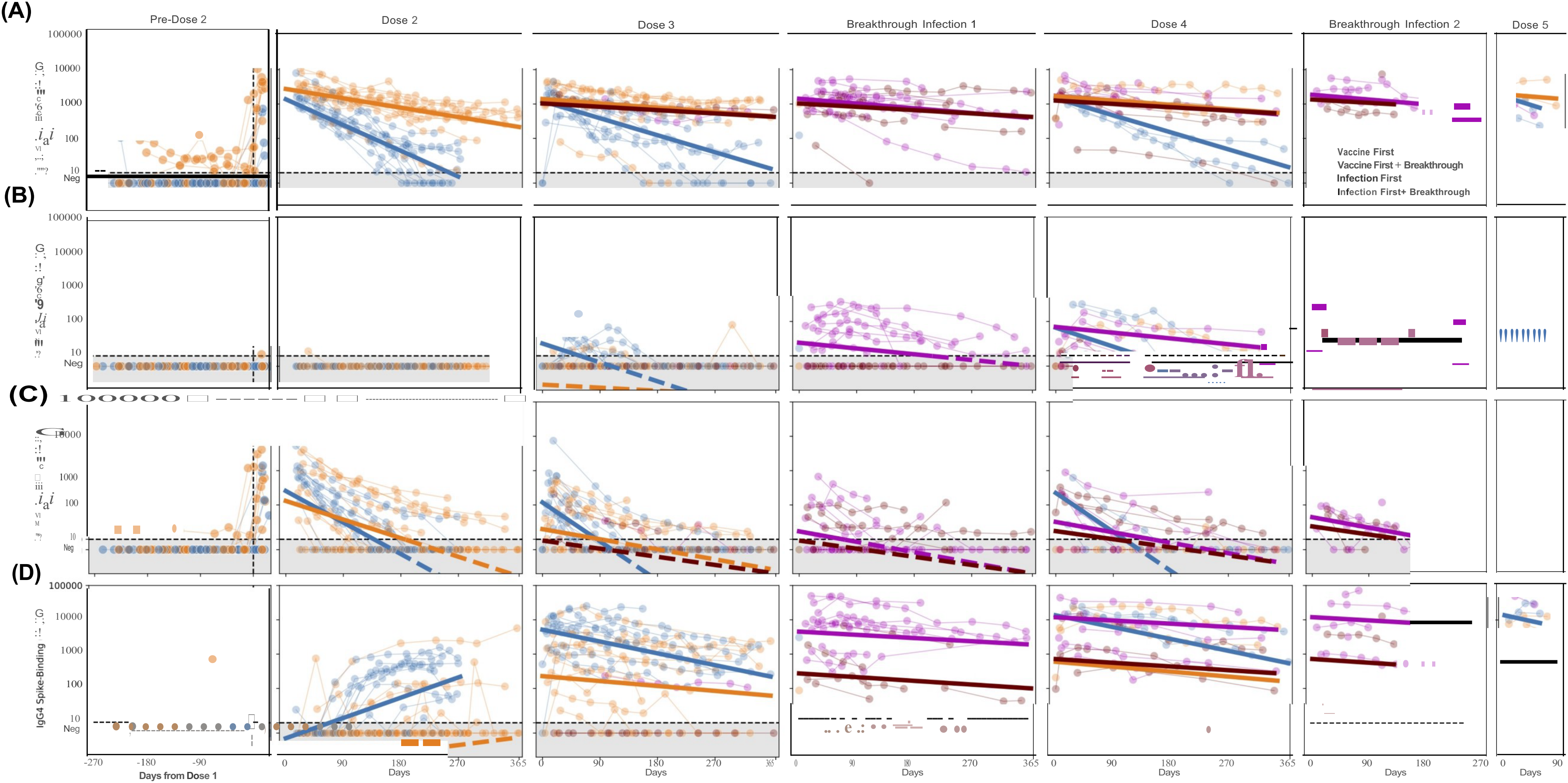
Spike-specific IgG subclass dynamics across exposure states. Longitudinal trajectories of SARS-CoV-2 spike-specific (**A**) IgG1, (**B**) IgG2, (**C**) IgG3, and (**D**) IgG4, reported as AUC, across the seven exposure states. Each point represents one serum sample, colored by trajectory group (vaccine-first, blue; vaccine-first with breakthrough, magenta; infection-first, orange; infection-first with breakthrough, brown); thin lines connect longitudinal samples from the same participant. Bold lines show linear regression fits with shaded 95% confidence intervals. In the pre–dose 2 panel, the x-axis indicates days from the first vaccine dose and the dashed vertical line marks dose 1; in all other panels, the x-axis indicates days since the corresponding exposure. Values below the LoD are plotted as "Neg." Model-derived peak, decay, and exposure estimates are shown in Table 3.

Spike-specific IgG4 behaved distinctly. IgG4 antibodies were already detectable after the second dose in nearly all infection-naïve participants. In contrast to IgG1 and IgG3, which declined within a year of the primary vaccination series, IgG4 continued to increase over the following months. Most hybrid-immune participants either failed to induce IgG4 antibodies or showed only moderate to low titers **(Fig. 3**, dose 2 to dose 3). Relative to pre-dose levels, all IgG subclasses were significantly increased by a fourth dose, with IgG2 and IgG4 increasing the most at 2.9-fold and 2.6-fold respectively (p<0.001), followed by IgG3 at 1.9-fold (p<0.001) and IgG1 more modestly at 1.2-fold (p=0.026; **Table 3**). A first breakthrough infection broadened the IgG subclass response in infection-naïve participants. These participants mounted IgG2 spike-specific antibodies and sustained high IgG4 antibody titers. IgG2 in hybrid-immune participants remained absent and IgG4 induction was low and short-lived. This pattern persisted through the fourth and fifth doses, with vaccine-first + breakthrough infection participants sustaining the most durable IgG4 antibody response (**Fig. 3**, breakthrough infection 1 to dose 5). Across exposures and including after breakthrough, IgG4 remained higher in the vaccine-first participants than infection-first participants, and peak values after dose 3 in particular were significantly lower (fold-change 0.04; p = 0.001), consistent with around half of the infection-first participants maintaining IgG4 at the limit of detection (**Table 3**). Although starting from a significantly lower peak post-dose 3, infection-first participants showed a slower decay of IgG4 antibodies compared to vaccine-first participants (−4.64 versus −1.93 log2/year; ∼2.6 versus ∼6.2 months; p < 0.001).

### Antibody avidity matures earlier with hybrid immunity and is lower against the antigenically distant XBB.1.5 spike

We also measured spike-binding avidity against ancestral SARS-CoV-2 and XBB.1.5 spike, considering an avidity index (AI) below 30% as weak (**Fig. 4 A and B**). Before the second dose, only two participants were above the 30% threshold. The two-dose regimen induced a rapid avidity maturation of antibodies in hybrid-immune participants, exhibiting an ancestral spike avidity increases above the 30% threshold to moderate levels whereas infection-naïve participants remained largely weak (<30%) against both spikes but matured over time **(Fig. 4 A)**. A third mRNA vaccine dose elevated ancestral-spike binding antibody avidity to high levels in both groups, but with faster decay in infection-naïve participants. A first breakthrough infection further increased ancestral-spike avidity to strong levels with comparable decay in both groups. Avidity against the antigenically distant XBB.1.5 spike **(Fig. 4 B)** remained moderate to weak throughout, and avidity in general was quite stable: ancestral-spike avidity peaked at 0.53 (53% AI) and changed only slowly thereafter (apparent half-life 21 months), with participants with prior infection showing a slower decline (ancestral SARS-CoV-2 p = 0.018, XBB.1.5 p = 0.008; **Table 3**). Because the avidity index is a ratio measured at a single serum dilution, this apparent decline may partly reflect falling antibody concentration rather than a loss of per-antibody avidity.

**Fig. 4.**
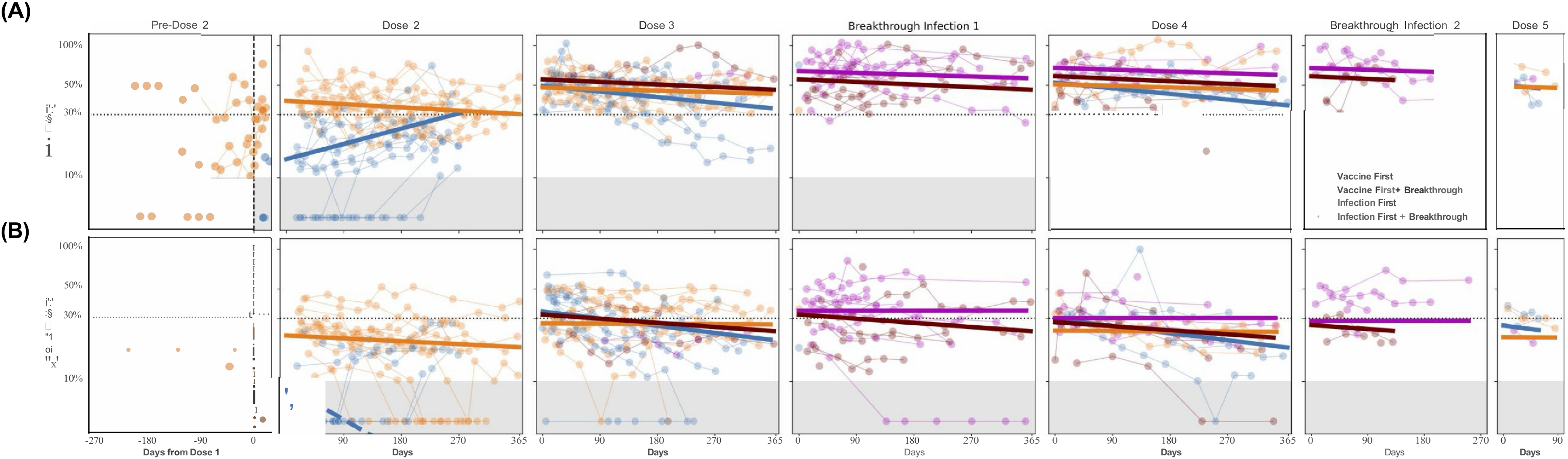
Maturation of antibody avidity across exposure states. Avidity indices of SARS-CoV-2 spike-binding antibodies against (**A**) wild-type (WT) and (**B**) XBB.1.5 spike, measured as the effect of urea (8M) chaotropic effect on antibodies binding and expressed as the percentage of an avidity index. The dotted horizontal line indicates the 30% avidity threshold below which avidity is considered low. Each point represents one serum sample, colored by trajectory group (vaccine-first, blue; vaccine-first with breakthrough, magenta; infection-first, orange; infection-first with breakthrough, brown); thin lines connect longitudinal samples from the same participant. Bold lines show linear regression fits with shaded 95% confidence intervals. In the pre–dose 2 panel, the x-axis indicates days from the first vaccine dose and the dashed vertical line marks dose 1; in all other panels, the x-axis indicates days since the corresponding exposure. Values below the LoD are plotted as "Neg." Model-derived peak, decay, and exposure estimates are shown in Table 3.

### SARS-CoV-2 hybrid immunity sustains SARS-CoV-1 cross-neutralization and Fc effector function

To assess cross-reactivity within the sarbecovirus subgenus, we measured SARS-CoV-1 pseudovirus entry inhibition **(Fig. 5 B)**. Before vaccination, cross-neutralizing SARS-CoV-1 antibodies were detectable in two participants with prior SARS-CoV-2 infection near the limit of detection. The SARS-CoV-1 peak was significantly higher after dose 2 in hybrid immune participants, but the peaks were statistically indistinguishable after a third dose. SARS-CoV-1 cross-neutralization decayed faster than SARS-CoV-2-specific neutralization in the full cohort **(Fig. 5 A and B)**. A subsequent breakthrough SARS-CoV-2 infection reduced the decay rate in infection-naïve participants of SARS-CoV-1 cross-neutralizing antibodies to similar levels in both groups. As observed with SARS-CoV-2 neutralizing antibody responses, participants with prior infection showed slower loss of SARS-CoV-1 cross-neutralizing antibody response (decay rate−5.46 versus −1.44 log2/year; half-life 2.2 versus 8.3 months; p < 0.001).

**Fig. 5.**
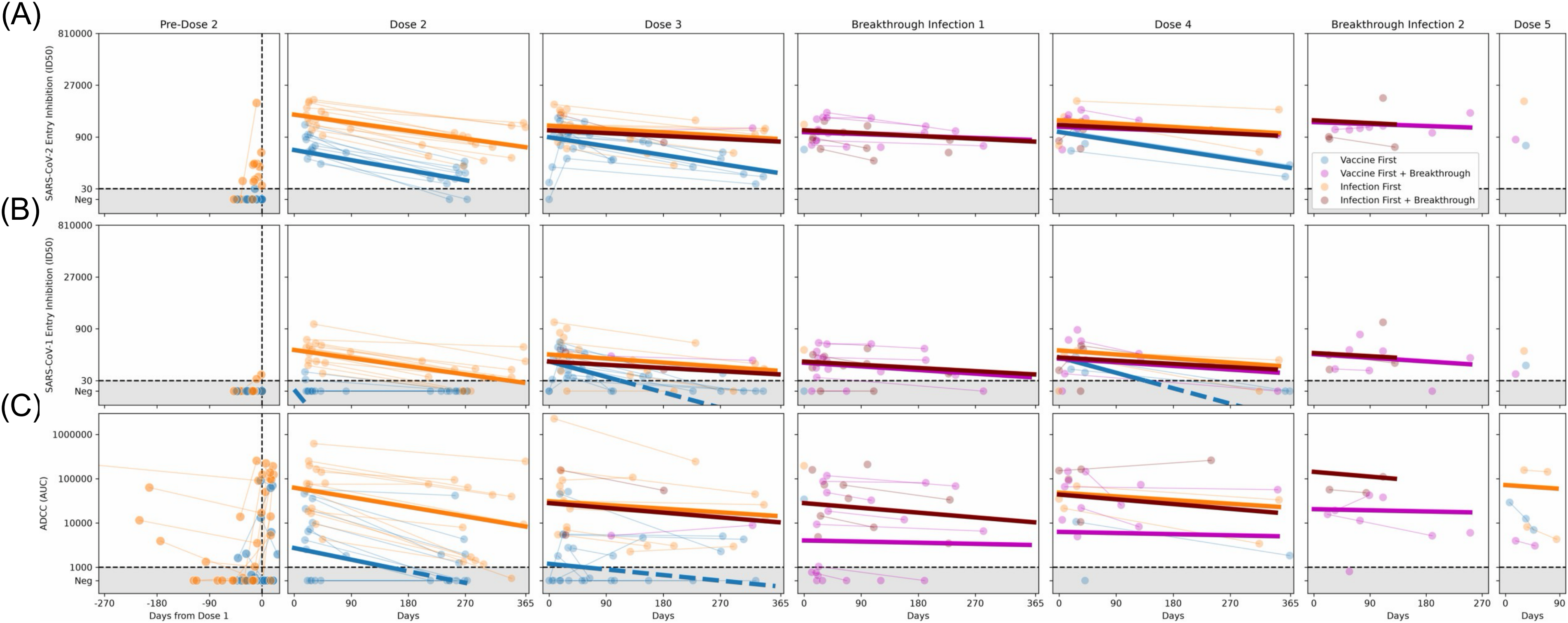
Sarbecovirus cross-neutralization and Fc effector function across exposure states. Longitudinal trajectories of (**A**) SARS-CoV-2 and (**B**) SARS-CoV-1 pseudovirus entry inhibition (ID50), and (**C**) antibody-dependent cellular cytotoxicity (ADCC, AUC), across the seven exposure states. Each point represents one serum sample, colored by trajectory group (vaccine-first, blue; vaccine-first with breakthrough, magenta; infection-first, orange; infection-first with breakthrough, brown); thin lines connect longitudinal samples from the same participant. Bold lines show linear regression fits with shaded 95% confidence intervals. In the pre-dose 2 panel, the x-axis indicates days from the first vaccine dose and the dashed vertical line marks dose 1; in all other panels, the x-axis indicates days since the corresponding exposure. Values below the LoD (ID50 titers of 1:30 for entry inhibition and AUC values below 1000) are plotted as "Neg" at half the LoD. Model-derived peak, decay, and exposure estimates are shown in Table 3.

SARS-CoV-2 spike-specific ADCC activity showed the largest infection-associated difference of any measure (**Fig. 5 C**). The second dose induced ADCC reporter activity uniformly in hybrid-immune participants, whereas in infection-naïve participants it was induced only partially and at lower levels. A third dose further elevated ADCC-active antibodies in hybrid-immune participants, who maintained higher and more durable ADCC antibody levels across all subsequent exposures, whereas infection-naïve participants showed only modest induction with low or undetectable titers and faster decay. In the mixed-effect model analysis, ADCC-active antibodies peaked 25.8-fold higher in infection-first participants (95% CI, 5.0–132; p < 0.001). Breakthrough infection in previously infection-naïve participants reduced but did not eliminate this gap. The wide confidence interval exposes substantial inter-participant variability. Unlike binding and neutralizing antibody responses, the ADCC-active antibody response difference between infection-first and vaccine-first groups was limited to peak magnitude rather than decay rate (prior-infection effect on decay +0.6 log2/year, p = 0.64).

### SARS-CoV-2 spike IgM, anti-PEG, and influenza virus antibody responses

In addition to IgG and IgA, we measured spike-specific IgM showing a minimal contribution in the overall response elicited by SARS-CoV-2 exposure events. IgM appeared only transiently at low titers around the second and third doses in a selection of participants, in both the infection-naïve and infection-experienced groups and was rarely detected afterward **(Fig. S1 A)**. Antibodies against PEG, a component of the mRNA-vaccine lipid nanoparticle, were already detectable before the second dose in both groups and increased modestly with vaccination but did not decay appreciably or increase further with later doses. Infection status had no effect on anti-PEG levels in the mixed-effects model (fold-change 0.59; p = 0.402) **(Fig. S1 B)**.

Binding antibodies to the seasonal influenza A virus H1, H3, and influenza B virus hemagglutinins were high and remained essentially unchanged across every SARS-CoV-2 exposure **(Fig. S2 A-C)**, indicating that repeated mRNA vaccination and breakthrough infection did not perturb pre-existing influenza virus immunity in this cohort.

### Saliva spike IgG mirrors the systemic response, whereas saliva secretory IgA is induced inconsistently by vaccination

To determine whether the systemic responses aligned with those mounted in the upper respiratory mucosa, we measured spike-binding IgG and secreted IgA (sIgA) in longitudinally collected saliva from the same participants.

Saliva spike-binding IgG was undetectable in all participants before their first exposure and increased in both groups post vaccination **(Fig. S3 A and B)**. In infection-first participants, saliva IgG was detectable at or shortly after the first vaccine dose and reached high magnitudes of antibodies, whereas in vaccine-first participants detectable responses appeared later and a substantial proportion of samples remained at the limit of detection throughout the primary series **(Fig. S3 A)**. In both groups, the magnitude of saliva spike-binding IgG was one to two orders of magnitude below the corresponding serum IgG, and individual trajectories aligned with the serum response shortly increasing after each exposure.

Saliva spike-binding sIgA behaved differently **(Fig. S3 C and D)**. These antibodies were absent before exposure in both groups and were induced only sporadically by intramuscular vaccination. In vaccine-first participants, sIgA remained at or near the limit of detection throughout the primary and first booster series. Breakthrough infection induced potent and long-lived saliva spike-binding sIgA antibodies **(Fig. S3C)**. Infection-first participants showed detectable spike-binding sIgA at moderate levels, which persisted but fluctuated around the limit of detection in many participants **(Fig. S3D)**.

### Spike-specific IgG4 correlates with antibody magnitude but not with ADCC activity

We next examined how the individual measurements related to one another and evaluated pairwise correlations among all analytes at each exposure **(Fig. 6 A-D)**. Most antibody responses were highly coordinated and synchronized. Spike and RBD binding, live-virus and pseudovirus neutralization, and ADCC were strongly correlated with one another and with IgG1, the dominant IgG subclass, so that participants with high binding titers generally also had strong neutralization and ADCC responses. This coordinated response pattern was evident from the second vaccine dose through the fourth dose and following breakthrough infection.

**Fig. 6.**
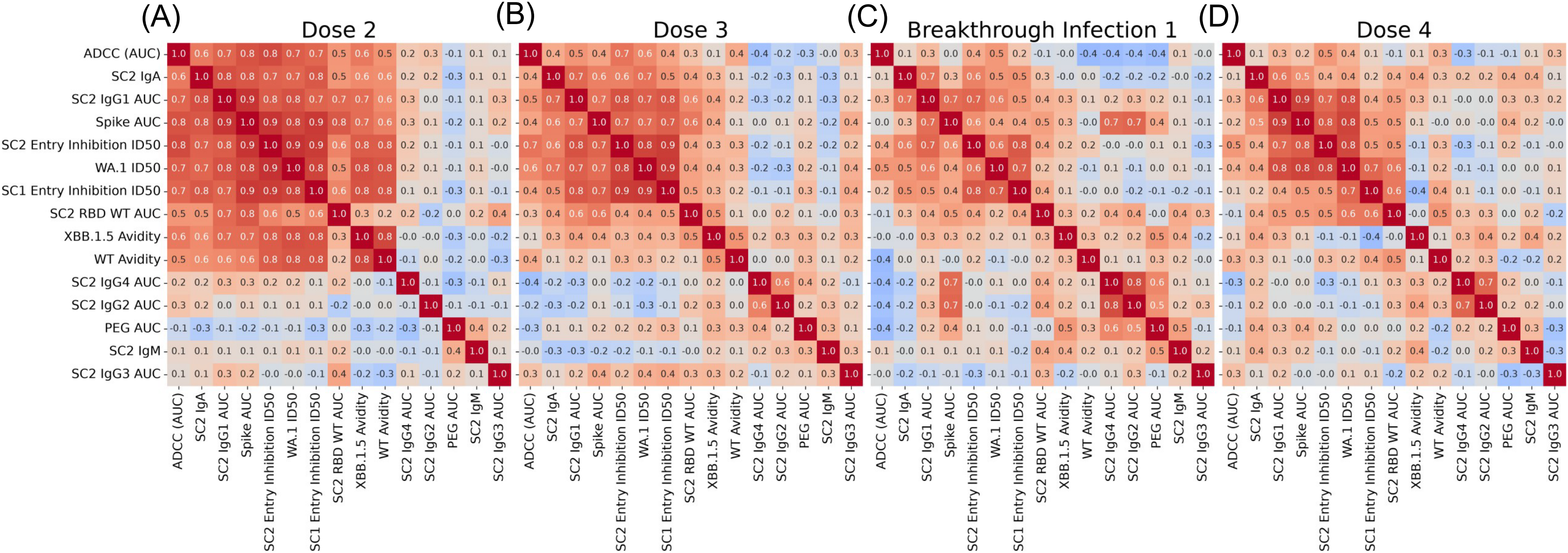
Correlation structure of the serological response by exposure state. Pairwise Spearman correlation coefficients among all serological parameters, computed across one sample per participant collected between 7 and 180 days after (**A**) dose 2, (**B**) dose 3, (**C**) breakthrough infection 1, and (**D**) dose 4. Cell color indicates the direction and strength of correlation (red: positive, blue: negative), as shown by the associated scale, with coefficients included in each cell. Parameters are ordered identically in each matrix according to optimal leaf ordering based on complete hierarchical clustering of the combined dataset using Euclidean distance.

In contrast, correlations involving less abundant antibody isotypes and subclasses were weaker and less consistent. IgG3, IgM, and anti-PEG antibodies showed limited association with the broader antibody response profile. IgG2 correlated primarily with IgG4 after the third vaccine dose, coinciding with the induction of both subclasses following booster vaccination.

IgG4 represented a clear exception within the overall correlation structure. Once induced after the third vaccine dose, IgG4 levels correlated positively with spike-binding antibody levels and neutralization titers. However, IgG4 did not correlate with ADCC activity. IgG4 engages poorly FcγRIIIa receptors [6], so this dissociation between spike IgG4 and ADCC antibodies raises the possibility that repeated boosting builds a spike-binding response that is progressively less able to recruit effector function.

Nevertheless, this correlation taken across participants at one timepoint may not reflect the within-participant relationship between IgG4 skewing and Fc effector function as IgG4 accumulates over successive doses, and the functional effect of IgG4 is not fixed; it varies with the total amount of antibody present, with Fcγ-receptor genotype, and with the viral variant being targeted [18].

## Discussion

In this longitudinal study, we followed a cohort over three years. We found that in infection-naïve individuals, repeated SARS-CoV-2 mRNA vaccination induced class-switching toward spike-specific IgG4, detectable already after the two-dose primary series. This IgG-4 skewing was reduced in individuals who were infected with SARS-Cov-2 prior to vaccination. The IgG4 class switch after repeated mRNA vaccination has been described previously [5, 7], as has its dependence on infection history [8, 19]. Our findings extend these observations by showing that the effect is durable and consistent, persisting across multiple booster doses and a breakthrough infection over three and a half years. Infection-naïve participants exhibited higher spike-specific IgG4 than previously infected participants after each dose and after breakthrough infection, with the fourth mRNA vaccine dose eliciting a significant fold-increase of IgG4 while the remaining subclasses were largely unchanged or declined. This pattern is consistent with IgG4 accumulating following cumulative antigen exposure rather than in response to an individual dose. Spike-specific IgG4 increased between doses, and germinal center reactions have been reported to persist for five to six months after mRNA vaccination, implying antigen persistence over that interval [20]. A comparable IgG4 bias arises wherever antigen persists, as in allergen immunotherapy [10], Ebola virus disease [11] and Puumala orthohantavirus infection [12]. The IgG4 increased with reciprocal kinetics to the waning of IgG1 and IgG3, as expected for sequential class switching. The mechanism by which infection restrains switching cannot be determined from the presented findings. One possibility is that the sequence of exposure is decisive, with an infection-imprinted memory B cell and germinal-center response [21, 22] resisting the skewing imposed by repeated mRNA doses. The switch itself has been reported to depend on interleukin (IL)-4, IL-13, and tumor necrosis factor α (TNFα) signaling [23]. Here, we did not examine the B cell compartment, and therefore this remains to be tested.

Whether IgG4 skewing carries a functional cost remains the central open question, which our findings raise but do not resolve. IgG4 engages poorly activating FcγRIIIa receptors [6], and repeated mRNA vaccination has been associated with reduced antibody-dependent phagocytosis and complement deposition as IgG4 levels are boosted [5]. Consistent with this, independent cohorts have reported reduced NK-cell activation and complement deposition in proportion to an increasing IgG4/IgG1 ratio in older adults [24], and higher IgG4 levels associated with an increased risk of breakthrough infection [19, 25]. However, these are observational associations and do not establish that IgG4 causally reduces protection. A precedent exists in HIV-1 vaccination, in which repeated recombinant gp120 vaccine boosting in the VAX003 clinical trial selectively induced IgG4 and reduced Fc-effector activity relative to the IgG3-biased RV144 regimen [9]. The functional consequence of elevated IgG4 is nonetheless context-dependent, varying with total spike-specific titer, FcγR polymorphism, and the antigenic distance of the target, and at low antibody titers IgG4 may enhance rather than impair phagocytosis [18]. The absence of a correlation between IgG4 and ADCC in our pooled, cross-sectional analysis therefore does not demonstrate that IgG4 is functionally inert. Resolving this question will require within-participant functional studies in a larger cohort, particularly among repeatedly boosted, infection-naïve individuals, with direct implications for booster design. So far, reduction in protection due to the IgG4 switch has not become apparent as mRNA COVID-19 vaccine booster doses show good effectiveness in annual studies [26–28].

Beyond IgG4, the principal difference between the two groups was in the durability of the response rather than its peak magnitude. Participants with prior SARS-CoV-2 infection had higher binding, neutralizing, and IgA titers early in the vaccination series, but this difference was substantially reduced after the third dose, once responses in infection-naïve participants reached comparable levels. A similar convergence was recently described in a separate three-year cohort, in which previously infected and naïve participants developed comparable humoral responses by 17 months after a three-dose series, even though prior infection exhibited a distinct imprint on the memory B cell compartment [29]. This convergence may explain why the mixed-effects model detected no effect of prior infection on the post–dose 3 binding peak despite the clear difference between groups before the booster, and it is consistent with the waning-then-plateau kinetics reported by others [3, 4]. Durability, by contrast, did not converge in previously infected participants, binding, neutralizing, and IgG subclass responses decayed two- to threefold more slowly, as did SARS-CoV-2 and, more modestly, SARS-CoV-1 cross-neutralizing responses. Effector function antibody response was the exception; ADCC antibody reactivity was higher in previously infected participants at the post–dose 3 peak but decayed at a similar rate in both groups, consistent with reports that hybrid immunity generates stronger and broader Fc-effector responses than vaccination alone [30]. Together, the slower decay and broader reactivity we observed in participants with prior infection are consistent with the stronger and more durable protection that hybrid immunity has been shown to provide in population studies [31]. Spike-specific serum IgA was poorly induced by intramuscular vaccination but was strongly induced by infection and, transiently, by breakthrough infection [32]. At the mucosa, vaccination affected the two isotypes unevenly. Saliva spike-binding IgG was induced in both groups and followed the serum response at lower magnitude, which aligned with the expected induction of serum-derived IgG reaching the oral cavity passively rather than antibody produced at the mucosa itself. Spike-specific secretory IgA behaved independently, it was elicited inconsistently by vaccination and appeared most reliably after breakthrough infection. This divergence between the two mucosal isotypes, measured in the same samples, is consistent with the separation reported previously, in which parenteral boosting raises salivary IgG while leaving secretory IgA largely unchanged, whereas breakthrough infection raises both [14, 15, 33]. Mucosal secretory IgA has been associated with protection against infection and with lower viral replication in those who do become infected [34], yet an intramuscular-only schedule leaves it largely unaddressed. Mucosal or intranasal boosting should be tested relying on secretory IgA as the endpoint, rather than total salivary antibodies which would be dominated by the serum-derived IgG signal.

Cross-reactive breadth was limited: SARS-CoV-1 cross-neutralization was boosted by infection but increased only modestly with further ancestral-spike exposures and waned quickly. Binding antibody avidity matured against the ancestral spike but stayed weak against the distant XBB.1.5 spike [35, 36]. Repeated spike boosting thus built little durable breadth against SARS-CoV-1 in this cohort, even if neutralization of recent variants is partly retained [37] Broader breadth may instead require heterologous or variant-updated immunogens [38, 39].

This study has several limitations. Although the cohort was exhaustively sampled, the number of participants (n = 30) limits statistical power for subgroup and interaction effects in the mixed-effects model, most notably the IgG4 peak comparison, which did not reach significance despite a consistent between-group difference. Antibody decay was modeled as a single rate per analyte, which simplifies the two-phase kinetics of SARS-CoV-2 antibodies [4]. The resulting half-lives should be interpreted as average slopes from the post–dose 3 peak rather than as plateau values. Our study used saliva to measure mucosal immunity, which represents oral rather than nasal immunity. A previous study reported that salivary sIgA correlates well with nasal sIgA, but nasal secretions contain higher antibody levels and help discriminate between previously infected and infection-naïve individuals [40, 41]. Therefore, undetectable sIgA in saliva may reflect lower sensitivity rather than true absence of mucosal IgA. However, our mucosal findings cannot be extrapolated to the nasal mucosa without direct measurement. The prior influenza virus exposure history of the participants was not available, which limits interpretation of the influenza virus response and prevents conclusions regarding co-administration of influenza virus and SARS-CoV-2 vaccines. Finally, we assessed antibody levels and Fc-effector function but not the B cell or T cell compartments, which would provide mechanistic insight into the class switching and durability described here. Also, we did not analyze clinical outcomes, so these antibody patterns cannot be associated with protection.

In summary, prior immune history shapes both the magnitude and the durability of the SARS-CoV-2 antibody response over several years. Repeated mRNA vaccine boosting skewed infection-naïve individuals toward IgG4 class switching, whereas prior infection produced a more durable and broadly reactive response with low IgG4 levels. Whether this IgG4 shift compromises protection, and whether vaccination schedules can be designed to limit it, remain important open questions to be investigated.

## Materials and Methods

### Study cohort and sampling

The observational longitudinal PARIS Study (Protection Associated with Rapid Immune response to SARS-CoV-2) enrolled adult individuals who worked at the Mount Sinai Health System (MSHS) in New York City in April 2020 [3, 4]. The study protocol IRB-20-03374 / STUDY-20-00442 was approved by the Institutional Review Board of the Mount Sinai Hospital. All study participants signed written informed consent forms prior to providing data or biospecimen. Thirty PARIS participants were selected based on their average responses and the availability of continuous longitudinal follow up for approximately 3–3.5 years. Fifteen of the selected participants were infection-naïve and fifteen had documented SARS-CoV-2 infection before their first mRNA vaccination (baseline infection status: vaccine-first or infection-first). All participants received SARS-CoV-2 mRNA vaccine (BNT162b2 or mRNA-1273) with individually variable primary and booster schedules up to a fifth dose; a subset experienced one or more breakthrough infections. A total of 932 serum samples were collected (median 31 per participant; range 22–41). In addition to serum, saliva samples (n = 891) were collected by passive drool or Salivette® absorbent roll from an expanded cohort of n = 60, including all 30 participants in the serology cohort. Sampling was slightly less dense but spanned the same follow-up period (median = 15 per participant; range [11–16]) (**Fig. S4**).

Every biospecimen was annotated with the days elapsed to each prior dose and infection, number of infections, and pre-vaccine infection status (see **Table S2** for sample-level metadata).

### Cells and recombinant proteins

#### Cell lines

Vero.E6 cells overexpressing transmembrane serine protease 2 (TMPRSS2) were cultured at 37°C and 5% CO_2_ in Dulbecco’s modified Eagle medium (DMEM; Thermo Fisher Scientific) supplemented with 10% fetal bovine serum (FBS), 1x non-essential amino acids, 100 U/mL penicillin, 100 µg/mL normocin (InvivoGen), and 3 µg/mL puromycin (InvivoGen). Human embryonic kidney 293T (HEK-293T) cells (ATCC, CRL-3216) and HEK-293T cells stably expressing angiotensin-converting enzyme 2 (ACE2) and TMPRSS2 (HEK-293T-ACE2-TMPRSS2) (BEI Resources, NR-55293) were maintained in DMEM (Corning, 10-013-CV) supplemented with 10% heat-inactivated FBS (GeminiBio, 100-106), 1% L-glutamine (Corning, 25-005-CI), and 1% penicillin-streptomycin (100 U/mL penicillin, 100 µg/mL streptomycin; Corning, 30-002-CI) at 37°C and 5% CO_2_. Expi293F cells (Gibco, A14527) were maintained in Expi293 Expression Medium (Gibco, A1435102). Sf9 insect cells were grown in Trichoplusia ni medium–Formulation Hink (TNM-FH; Gemini Bioproducts) with 10% FBS and penicillin-streptomycin (100 U/mL and 100 µg/mL, respectively); BTI-TN-5B1-4 (High Five) cells were grown in serum-free SFX medium (HyClone) with 1% penicillin-streptomycin.

### Recombinant proteins

SARS-CoV-2 spike (ancestral Wuhan-1 and XBB.1.5) and RBD (Wuhan-1) sequences were cloned into pCAGGS and expressed in Expi293F cells using the ExpiFectamine 293 Transfection Kit (Thermo Fisher Scientific). Supernatants were harvested 3 days post-transfection, clarified (4000 x g), filtered, and purified over nickel-nitrilotriacetic acid (Ni-NTA) agarose (Qiagen). Proteins were concentrated (Amicon Ultracell, EMD Millipore), buffer-exchanged into phosphate-buffered saline (PBS; pH 7.4), verified by sodium dodecyl sulfate–polyacrylamide gel electrophoresis (SDS-PAGE; 5–20% gradient; Bio-Rad), and stored at −80°C [42].

Recombinant influenza hemagglutinins (A/Guangdong-Maonan/SWL1536/2019 [H1N1], A/Hong Kong/2671/2019 [H3N2], B/Washington/02/2019 [B/Victoria]), corresponding to the 2020–2021 Northern Hemisphere vaccine strains, were expressed in the baculovirus system as described previously [43].

### Replication-competent SARS-CoV-2 isolates

The SARS-CoV-2 isolate USA-WA.1/2020 was used as a wild-type (ancestral) reference (BEI Resources, NR-52281) expanded and titrated on Vero.E6 cells under biosafety level 3 (BSL-3) containment.

### Production and titration of single cycle pseudoviruses

Coronavirus spike-pseudotyped luciferase reporter lentiviruses were produced in HEK-293T cells (10^6^ per 10cm plate) transfected with polyethylenimine (Polysciences, 23966) [44] and pCAGGS SARS-CoV-2 Spike CO or pCG SARS-CoV-1 S (humanized) C-V5 IRES GFP (from Dr. Frank Kirchhoff, University of Ulm), together with pNL Gag-Pol (from Dr. Paul Bieniasz, Rockefeller University) and pHR’ CMV Luciferase (VRC-5601) [45] at a 1:16:16 ratio. Media were replaced 24 h post-transfection; supernatants were harvested at 48 h, filtered (0.45 µm), aliquoted, and stored at −80°C. Particles were titrated on HEK-293T-ACE2-TMPRSS2 cells with luciferase read 48 h post-infection (Luciferase Assay System, Promega E4530; VICTOR3 reader). An infectious dose giving ∼100-fold signal over background was selected for entry inhibition [46].

### Enzyme-linked immunosorbent assay (ELISA)

Ninety-six-well plates were coated with recombinant antigens (SARS-CoV-2 spike, RBD, XBB.1.5 spike, or influenza hemagglutinin) at 2 µg/mL (50 µL/well) in PBS overnight at 4°C, washed 3x with PBS-T (0.1% Tween-20), and blocked with 3% non-fat milk in PBS-T for 1 h at room temperature. Heat-inactivated human serum was added from 1:100 in 3-fold serial dilutions in 1% milk PBS-T and incubated 2 h at room temperature (RT). After washing, horseradish peroxidase (HRP)-conjugated anti-human IgG (Fab-specific; Sigma-Aldrich A0293), IgM (Southern Biotech 2020-05), or IgA (Sigma-Aldrich A0295) were added at 1:3000, 1:8000, and 1:9000, respectively, in 1% milk PBS-T. For IgG subclasses IgG1 (Southern-Biotech, Cat. No. 9054-05), IgG2 (Southern-Biotech, Cat. No. 9060-05), IgG3 (Southern-Biotech, Cat. No. 9210-05) and IgG4 (Southern-Biotech, Cat. No. 9200-05), the HRP-conjugated mouse anti-human secondary antibody (Fc-specific) was diluted to 1:5000 in dilution buffer. Plates were incubated 1 h at room temperature, washed (3x for spike/RBD; 4x with shaking for influenza HA), developed with 100 µl/well of OPD (o-phenylenediamine dihydrochloride) substrate (Sigmafast OPD; Sigma-Aldrich) added. The reaction was stopped with 3M HCl (50µl/well) after 10 min, and read at 490 nm (Synergy 4, BioTek).

For avidity, Immulon 4HBX plates (Thermo Fisher Scientific) were coated, blocked, and incubated with human serum as described above. After serum incubation, plates were washed 3x (225 µL/well PBS-T); 8 M urea (50 µL/well) was added to treated wells and 1x PBS (50 µL/well) to untreated wells for 10 min, followed by 3x washing, then developed as above. Urea-treated and untreated wells were assayed on the same plate to avoid plate-to-plate variation. The avidity index was calculated as the ratio of binding in urea-treated to untreated wells, expressed as a percentage.

Anti-PEG IgG was measured as described previously [47]. Briefly, 96-well polystyrene plates were coated overnight at 4 °C with mPEG-BSA (20 kDa PEG) at 2 µg/mL and blocked with 3% non-fat milk in PBS. Sera were diluted two-fold in 1% non-fat milk in PBS from a starting dilution of 1:50 and incubated for 2 h, followed by goat anti-human IgG (Fab-specific)-HRP (Sigma-Aldrich) at 1:3,000 for 1 h. Plates were developed with SigmaFast OPD for 10 min, stopped with 3 M HCl, and read at 490 nm (Synergy 4, BioTek). Tween-20 was omitted from all wash and antibody dilution buffers and washes were performed with PBS alone, because PEG-like structures present in the detergent compete for anti-PEG antibodies. Binding is reported as area under the curve (AUC).

### Mucosal antibody ELISA

Immulon-4 HBX 96-well microtiter plates (Thermo Fisher Scientific, #3855) were coated overnight at 4 °C with recombinant SARS-CoV-2 spike protein (2 μg/mL in PBS) for the measurements of saliva IgG and secretory IgA (sIgA). To determine the total IgA concentration within each saliva sample, separate plates were coated with 250 ng/well of goat anti-human IgA (Bethyl Laboratories, #A80-102A). A detailed description of the ELISA procedure was described previously[15, 48]. The next morning, well contents were discarded and plates were blocked with 200 μL/well of 5 % non-fat milk in PBS containing 0.1 % Tween 20 (PBS-T) for one hour at RT. After blocking, 50 μL of saliva samples (starting at 1:2 dilution followed by two-fold serial dilution in 2.5 % non-fat milk in PBS-T) were added to the plates. An SIgA version of CR3022 monoclonal antibody [49] was used as a positive control. For IgA measurement, the incubation was carried out for two hours at RT. After 3 washes with 200 μL/well of PBS-T, 50 μL of goat anti-Human IgA (α-chain specific)-horeseradish peroxidase (HRP) conjugated (A0295, Sigma-Aldrich) diluted to 1:3000 was added to each well and incubated at RT for 1 h. For IgG measurement, the reaction of samples with antigen was conducted at RT for 2 h. After washing with PBST three times, 50 μL of HRP-labeled goat anti-human IgG (H + L) antibody (Fisher Scientific, #PI31412) diluted to 0.32 μg/mL with 2.5 % non-fat milk in PBST was added to each well and incubated at RT for 1 h. For SIgA measurement, the plates were incubated with the samples overnight at 4 °C. After washing with PBS-T, 50 μL of mouse anti-human secretory IgA antibody (HP6141, MilliporeSigma) diluted to 5 μg/mL was added to each well and incubated at RT for 2 h. The plates were washed again with PBS-T and 50 μL of goat anti-mouse IgG Fc antibody-HRP conjugated (31,439, Invitrogen) was added to each well and incubated at RT for 1 h. Following incubation with HRP-labeled antibody, all set of plates, were washed with PBS-T and 100 μL of SIGMAFAST *o*-phenylenediamine dihydrochloride (OPD) substrate solution (Sigma-Aldrich) was added to each well. Ten minutes after incubation with OPD solution at RT, 50 μL of 3 N hydrochloric acid (HCl) was added to each well to stop the reaction and the optical density (OD) at 490 nm was measured using Synergy4 microplate reader (BioTek). Baseline for each plate was determined by averaging the OD value of blank wells and adding 3 times the standard deviation. Binding curves for the samples were generated and area under the curve (AUC) values were calculated using GraphPad Prism 10, taking the baseline values into account. Purified human plasma IgA (EMD Millipore, #401098) was diluted (starting at 500 ng/ml and serially diluted two-fold) and was used as standard. A five-parameter logistic fit was conducted on the standard curve and IgA concentrations within saliva samples were calculated. Antigen-specific sIgA AUC values were adjusted by dividing the values by total IgA concentration within saliva samples (adjusted AUC).

### Microneutralization assays with replication-competent SARS-CoV-2 isolates

Ninety-six-well plates were seeded with 20,000 TMPRSS2-overexpressing cells per well in DMEM and incubated overnight at 37°C, 5% CO2. Sera were diluted in 1x minimum essential medium (MEM) containing 0.21% bovine serum albumin (BSA), 100 U/mL penicillin, 100 µg/mL streptomycin, 0.12% sodium bicarbonate, 1% L-glutamine and 1% 4-(2-hydroxyethyl)-1-piperazineethanesulfonic acid (HEPES), from 1:10 in 3-fold steps to 1:7,290. All infectious work was performed in BSL-3 facility. Diluted virus (10,000 half-maximum tissue culture infection dilution per mL (TCID_50_/mL); 80 µL) was mixed with 80 µL diluted serum and incubated 1h at room temperature. After this incubation, cell plates were retrieved from the incubator, and cell culture media was aspirated. The virus-serum mix (120 µL/well) was gently dispensed down the side of the wells of the cell plates After the inoculum was added to the cell plates, they were returned to the incubator at 37°C with 5% CO_2_ to incubate for an hour. The inoculum was aspirated, and 100 µL of the initial serial dilutions was carefully added to the corresponding wells of the cell. An additional 100 µL/well of 1x MEM with 2% FBS was added to each well for a final volume of 200 µL/well. Cell plates were then incubated for 48 h at 37°C with 5% CO_2_.

Under BSL-3 conditions, cells were fixed by aspirating the virus-antibody mix and adding 170 µl of formaldehyde with 10% methanol for 24h at 4°C. After this inactivation step, nucleoprotein staining was performed. Briefly, cell plates are washed with 200 µL/well of PBS. Following this, the cell membranes were permeabilized by adding 150 µL/well of 0.1% Triton X-100 in PBS for 15 minutes at room temperature. Plates were washed with 200 µL/well of PBS and blocked using 3% BSA (MP Biomedicals) solution in PBS for 1 h at room temperature. One hundred microliters per well of 1 µg/mL biotinylated anti-NP 1C7C7 antibody (mouse anti-SARS NP monoclonal antibody produced at the Icahn School of Medicine at Mount Sinai) diluted in 1% BSA-PBS was added to the plates for 2 h at room temperature. Plates were then washed 2x with 200 µL/well of PBS, and 100 µL/well of HRP-streptavidin (Thermo Fisher Scientific) diluted 1:2,000 in 1% BSA-PBS was added for 1 h at room temperature. Plates were washed 2x with 200 µL/well of PBS, and 100 µL/well of OPD solution (Sigmafast OPD, Sigma-Aldrich) was incubated with the plates for 10 minutes. The reaction was stopped with 50 µL/well of 3M HCl (Thermo Fisher Scientific). OD was measured at 490 nm using a Synergy 4 (BioTek) plate reader. Results were reported as 50% inhibitor dilution (ID_50_). The limit of detection (LoD) of the assay is the minimum dilution (1:10) of serum prior to the addition of the virus.

### Single-cycle pseudovirus-based SARS-CoV-1 and SARS-CoV-2 entry assays

Prior to their use in the luciferase-based entry inhibition assay, the human serum samples were heat-inactivated at 56°C for 45 minutes and centrifuged at 4,000 x *g* for 10 minutes. A day before infection, 293T-ACE2-TMPRSS2 cells were plated onto poly-L-lysine-coated black cell culture treated 96-well plates (Corning, 3916) at a density of 3×10^4^/well for the SARS-CoV-1 pseudotyped luciferase reporter lentivirus virus-like particle (VLP) assay and 2×10^4^/well for the SARS-CoV-2 one. On the day of infection, plasma samples were serially diluted (starting with a 1:10 dilution followed by six threefold dilution steps) in culture media containing either SARS-CoV-1 or SARS-CoV-2 spike pseudotyped VLPs and incubated for 45 minutes at 37°C with 5% CO2. The mixtures of plasma and pseudotyped VLPs were then transferred to a 96-well plate seeded with 293T-ACE2-TMPRSS2 target cells. Each plate included the following controls: serially diluted nevirapine as inhibition positive control, untreated (no plasma and no nevirapine) pseudotyped VLPs as positive control for infection, and uninfected and untreated 293T-ACE2-TMPRSS2 target cells as negative control. Luciferase activity was measured 48h post-infection in a VICTOR3 plate reader (PerkinElmer) using the Luciferase Assay System (Promega, E4530). The ID_50_ values calculated for the pseudovirus-based entry inhibition assays represent the titer (dilution) 50% inhibition midpoint of a 1-parameter logistic model fit using curve_fit (SciPy v1.18.1). Luminescence values were normalized for each plate using the positive and negative controls to fix the top and bottom, and Hill coefficients were fixed to 1 and 2 for SARS-CoV-1 pseudotyped VLPs and SARS-CoV-2 pseudotyped VLPs, respectively. Error was weighted using the sigma argument to reflect an approximately 10-fold increase in standard deviation between the negative and the positive controls.

### ADCC in vitro reporter assays

Vero.E6 cells were seeded in 96 well plates (Corning; 3340) at a seeding density of 2×10^4^ cells per well 24 h prior to infection with Newcastle disease virus (NDV)-HexaPro-S [42][50] at a multiplicity of infection (MOI) of 2. One hour later the inoculum was removed and replaced with 100μL of Roswell Park Memorial Institute (RPMI-1640) media (Thermofisher). 48 h later the media was removed and replaced with 25 μL of RMPI-1640 media supplemented with 2% low-IgG FBS (Promega). Heat-inactivated serum was serially diluted 1:3 in RPMI 1640 media from a starting dilution of 1:50. Influenza virus hemagglutinin mAb CR9114 was utilized as a negative control [51]. 3×10^6^ ADCC bioassay effector cells expressing the human FcγRIIIa receptors (Promega) were added per well and the cells were incubated at 37°C with 5% CO_2_ for 6 h. 75 μL of Bio-Glo luciferase reagent (Promega) was then added to each well and the luminescence was read in a Synergy 4 (BioTek) plate reader. The background luminescence reading was used to calculate area under the curve (AUC) using GraphPad Prism 10.

### Mixed-effects modeling

For each analyte, durability and exposure effects were estimated with a participant-level linear mixed-effects model with a random intercept per participant to account for repeated measures. Saliva spike-binding IgG and secretory IgA were analyzed descriptively and were not included in the mixed-effects model. The model was anchored to the post–dose 3 peak, from which a single global decay rate per analyte was estimated (log2 fold-change per year) and converted into a half-life in months; fixed effects estimated the effect of pre-vaccination infection on peak and decay rate, and the fold-change in peak for subsequent exposures (dose 4, dose 5, breakthrough infection 1, breakthrough infection 2) relative to the dose 3 reference. The model was fit on the full cohort with pre-vaccination infection status as a covariate; the breakthrough infection 1 and dose 2 versus dose 3 terms were estimated separately for infection-first and vaccine-first participants. Values were censored at the limit of detection for each assay. Estimates are reported with 95% credible intervals and p values. Weakly informative priors were used, with standard deviation of the prior for each coefficient set to 2.5 times the ratio of the standard deviation of the dependent variable and the standard deviation of the independent variable. Models were fit using pymc v6.3.2 in Python v3.14.10. Pooled analyte correlations (e.g., IgG4 versus ADCC) were assessed by Spearman correlation with Pandas v3.1.0 on paired non-missing observations and are descriptive only.

## Data Availability

All data produced in the present study are available upon reasonable request to the authors

## CONTRIBUTORS

Conceptualization: AA, VS, FK

Data curation: BL, GS, DB, ASGR, ZK, HVB, CG, AA, VS

Formal analysis: GS, CG, AA, VS

Funding acquisition: AFS, FK, VS

Investigation: AA, TY, BL, JE, MF, MVK, JM, DB, GS

Methodology: AA, HMK, LCFM

Project administration: KS, FK, VS

Resources: AA, FK, VS

Software: GS, BM, CG

Supervision: KS, CG, LCFM, AA, FK, VS

Validation: CG, AA, VS

Visualization: AA, CG, VS

Writing – original draft: AA, CG, FK, VS

Writing – review & editing: All authors.

All authors read and approved the final version of the manuscript.

## DATA SHARING STATEMENT

No custom code was used or developed for this study. All individual-level serology data (antibody titers for all participants, viruses, and timepoints) are available through ImmPort [will be provided upon official publication].

## ACKNOWLEDGMENTS

We thank all the study participants for their generous support of our research programs. This work was funded through the Viral Immunity and Vaccination (VIVA) Human Immunology Project Consortium (HIPC) (NIAID U19 AI168631) and through institutional support from the Mount Sinai Center for Vaccine Research and Pandemic Preparedness.

## Supplemental Figures

**Fig. S1.**
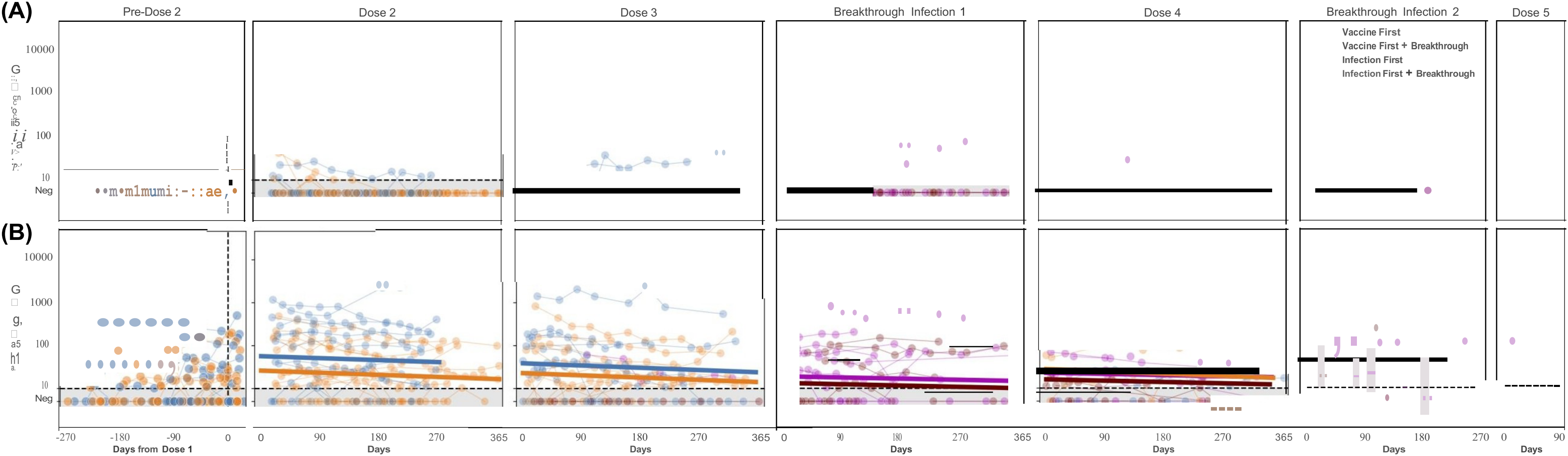
SARS-CoV-2 spike-specific IgM and anti-polyethylene glycol (PEG) antibody responses across exposure states. Longitudinal trajectories of (**A**) SARS-CoV-2 spike-specific IgM and (**B**) anti-PEG antibodies, reported as AUC, across the seven exposure states. Each point represents one serum sample, colored by trajectory group (vaccine-first, blue; vaccine-first with breakthrough, magenta; infection-first, orange; infection-first with breakthrough, brown); thin lines connect longitudinal samples from the same participant. Bold lines show linear regression fits with shaded 95% confidence intervals. In the pre–dose 2 panel, the x-axis indicates days from the first vaccine dose and the dashed vertical line marks dose 1; in all other panels, the x-axis indicates days since the corresponding exposure. Values below the limit of detection are plotted as "Neg." Model-derived peak, decay, and exposure estimates are shown in Table 3.

**Fig. S2.**
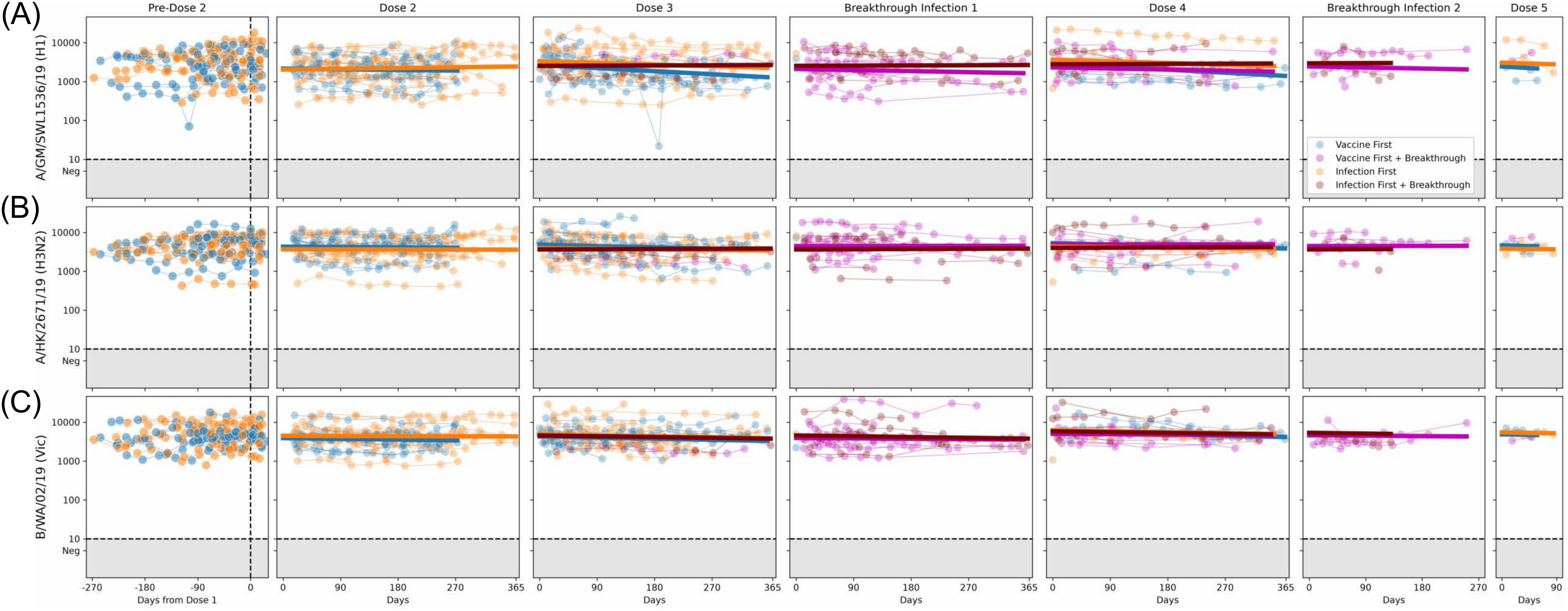
Seasonal influenza virus hemagglutinin (HA) binding across exposure states. Longitudinal trajectories of binding antibodies to influenza virus HA (**A**) A/GM/SWL1536/19 (A/Guangdong-Maonan/SWL1536/2019) (H1), (**B**) A/HK/2671/19 (A/Hong Kong/2671/2019) (H3), and (**C**) B/WA/02/19 (B/Washington/02/2019) (B-Victoria) hemagglutinins, reported as AUC, across the seven exposure states. Titers remained stable across all SARS-CoV-2 exposures. Each point represents one serum sample, colored by trajectory group (vaccine-first, blue; vaccine-first with breakthrough, magenta; infection-first, orange; infection-first with breakthrough, brown); thin lines connect longitudinal samples from the same participant. Bold lines show linear regression fits with shaded 95% confidence intervals. In the pre–dose 2 panel, the x-axis indicates days from the first vaccine dose and the dashed vertical line marks dose 1; in all other panels, the x-axis indicates days since the corresponding exposure. Values below the limit of detection are plotted as "Neg." Model-derived peak, decay, and exposure estimates are shown in Table 3.

**Fig. S3.**
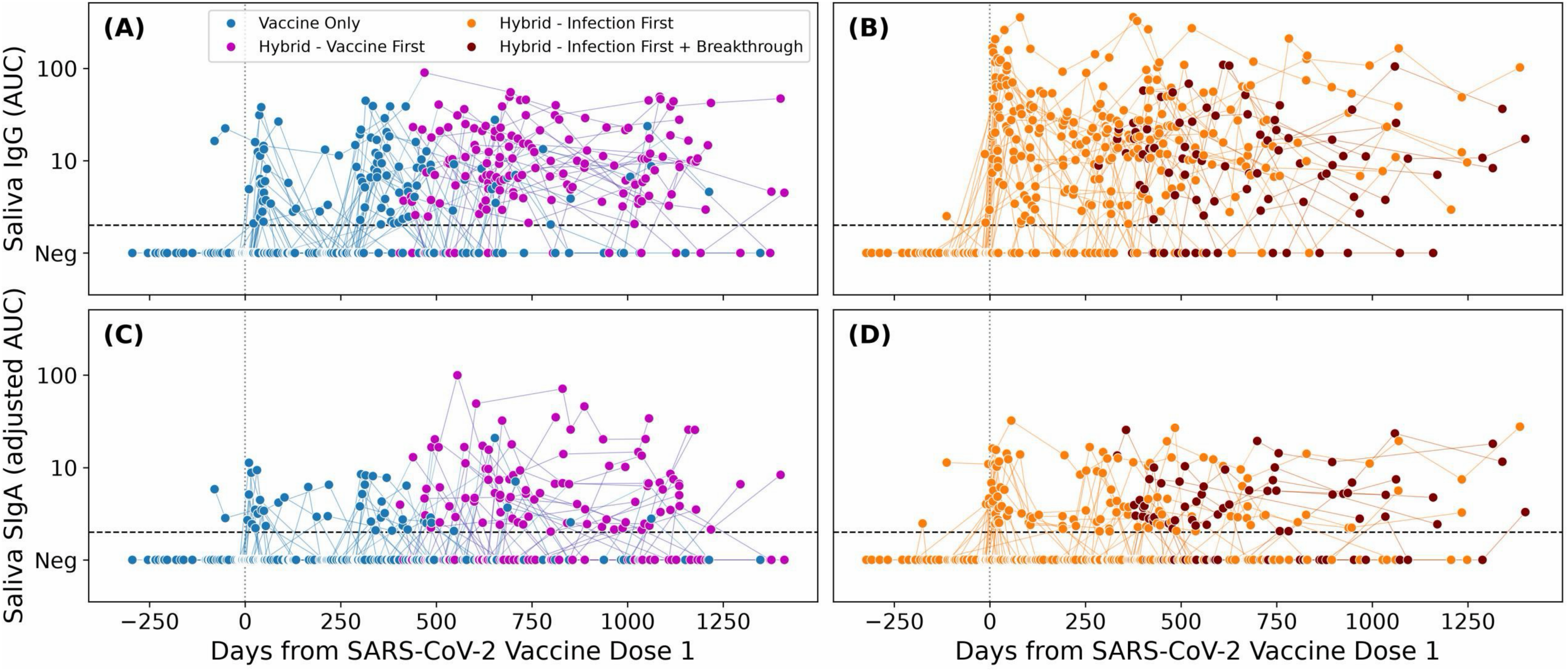
Saliva spike-binding IgG and secretory IgA across SARS-CoV-2 exposure states. Longitudinal trajectories of SARS-CoV-2 spike-binding (A, B) IgG and (C, D) secretory IgA (SIgA) in saliva, shown separately for participants who were infection-naïve before vaccination (A, C) and those with SARS-CoV-2 infection before their first vaccine dose (B, D). Binding is reported as area under the curve (AUC); sIgA responses are reported as adjusted AUC values, calculated by dividing the spike-specific sIgA AUC by the corresponding total salivary IgA concentration and multiplying by 100. Each point represents one saliva sample, colored by trajectory group (vaccine-first, blue; vaccine-first with breakthrough, magenta; infection-first, orange; infection-first with breakthrough, brown); thin lines connect longitudinal samples from the same participant. The x-axis indicates days from the first vaccine dose. The dashed horizontal line marks the limit of detection at an AUC of 2; values below it are plotted as "Neg." n = 891 saliva samples from 60 participants.

**Fig. S4.**
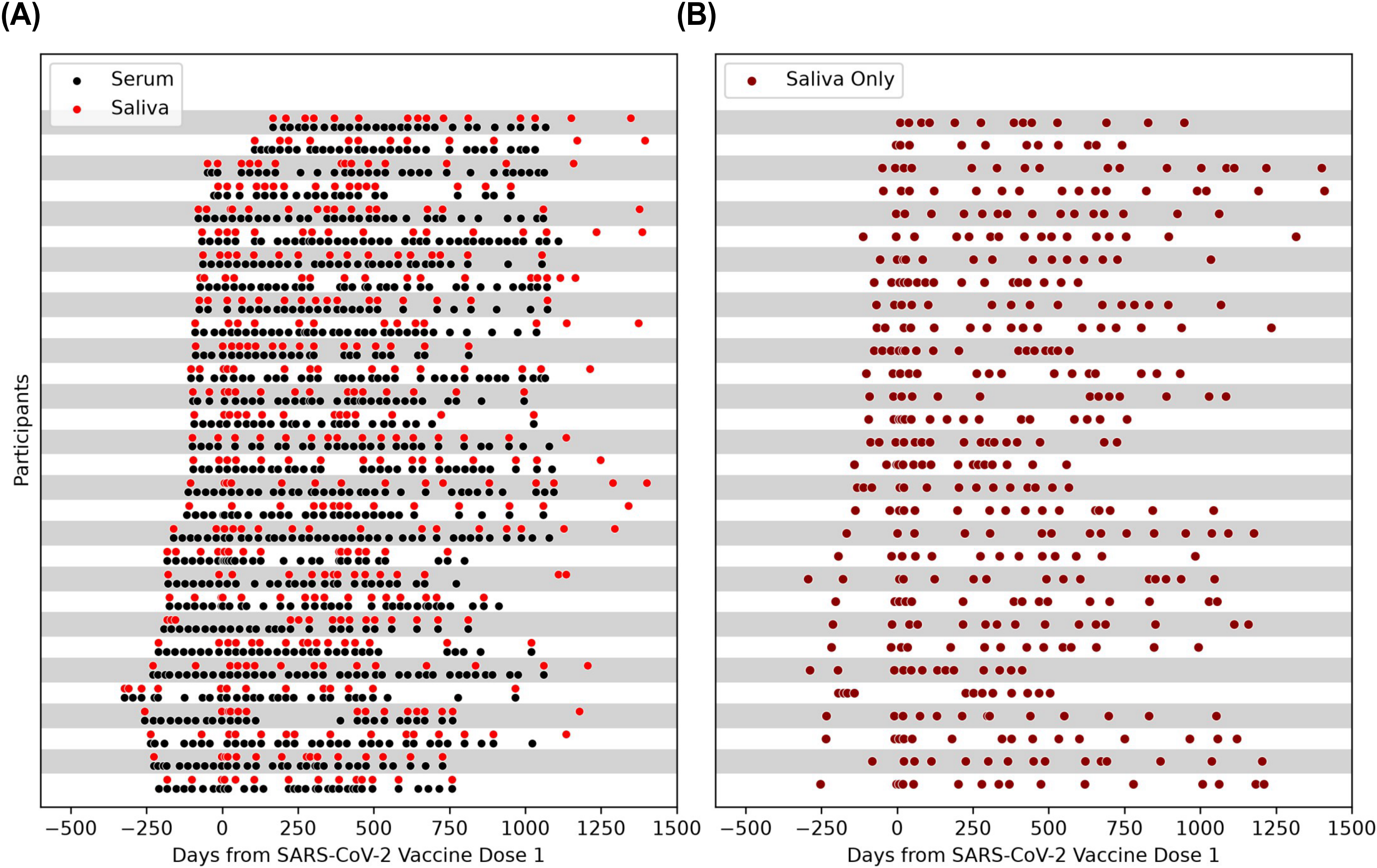
Longitudinal sampling for all 60 participants included in the sera and/or saliva analysis. Samples are colored based on biospecimen type, with serum and plasma in black and saliva in red. Participants in both cohorts are shown in in panel A, with samples from each participant in their own row, plotted against time from SARS-CoV-2 vaccine dose 1. Samples from participants in only the saliva cohort are displayed in panel B.

**Table S1. Complete mixed-effects model output for all serological parameters.** Full estimates from the model described in Table 3, reported with 95% confidence intervals for every term. In addition to the summary terms in Table 3, the table lists the effects of dose 5 and of the first and second breakthrough infections, the inter-participant variance, and the dose-2-versus-dose-3 and breakthrough-infection-1 terms estimated separately for infection-first and vaccine-first participants. Assay abbreviations are as in Table 3.

**Table S2. Sample-level metadata.** SARS-CoV-2 exposure histories for 1432 biospecimen from 60 participants tested for mucosal immunity (n=500), serological immunity (n=541), or both (n=391). Days between sample collection and exposure are reported for up to five SARS-CoV-2 vaccine doses and up to three SARS-CoV-2 infections

